# Picterus Jaundice Pro, a smartphone application for estimating bilirubin in newborns in Karachi, Pakistan: protocol for a prospective diagnostic validation study

**DOI:** 10.64898/2026.12.26.26371499

**Authors:** Saima Batool Afridi, Ali Shabbir Hussain, Musa Salar, Hashim Salar, Nazia Shamim, Hafsa Zaheer, Zahra Hoodbhoy, Arjumand Rizvi, Zoha Quraishi

## Abstract

**Introduction:** Severe neonatal hyperbilirubinaemia causes preventable death and disability, mostly where serum and transcutaneous bilirubin testing are scarce. Picterus Jaundice Pro estimates bilirubin from smartphone images of the chest taken with a colour calibration card. Results from other countries vary: sensitivity for serum bilirubin of 14.6 mg/dL (250 µmol/L) or more was 94% in Norway but 64% in darkly pigmented infants in Botswana. We found no published evaluation from Pakistan.

**Methods and analysis:** This prospective, single-centre validation study will enrol 531 infants born at 35 weeks or later, weighing 2000 g or more and aged over 24 hours and under 14 days, who are having blood taken for bilirubin at Aga Khan University Hospital, Karachi. Kramer score, transcutaneous bilirubin (TcB) and Picterus are measured, in that order, within 60 minutes before the blood draw. Picterus estimates are withheld from clinicians and laboratory staff. Total serum bilirubin (TSB) is the reference standard. The primary outcome is agreement between Picterus and TSB (mean difference and 95% limits of agreement). Secondary outcomes are sensitivity and specificity for TSB at or above the American Academy of Pediatrics 2022 phototherapy threshold and for TSB of 14.6 mg/dL or more, paired comparison with TcB and Kramer score, measurement failure, repeatability, and performance by skin tone. We will report blood tests avoided and cases missed per 1000 infants, counting failed measurements as referrals.

**Ethics and dissemination:** The Aga Khan University Ethics Review Committee approved the study (2025-12166-39243). Parents give written consent. Picterus results do not influence care. Findings, whatever their direction, will be submitted for open-access publication and shared with clinicians and families.

**Key messages:** *What is already known on this topic:* Picterus Jaundice Pro correlates with serum bilirubin, but it can underestimate high values and its sensitivity has varied widely between populations.

*What this study adds:* This study will measure how far the application can be trusted in newborns in Pakistan, using guideline treatment thresholds, a transcutaneous comparator and a full account of failed measurements.

*How this study might affect research, practice or policy:* The results will show whether the application could safely decide which infants need a blood test, what safety margin that would require, or whether it should not be used for this purpose.

## Introduction

Most newborns become visibly jaundiced in the first week of life, and in most of them it resolves without harm [1]. In a minority, unconjugated bilirubin rises far enough to injure the brain, causing acute encephalopathy, kernicterus or death [2]. This is preventable when high bilirubin is found early. In a large United States hospital network, universal predischarge screening was followed by fewer infants with extreme hyperbilirubinaemia [3]. The remaining burden falls mainly on low-income and middle-income countries [4]. In a community cohort in Karachi, bilirubin above 20 mg/dL was detected in 3.5 per 1000 live births, although only about a quarter of referred jaundiced infants had blood taken [5].

Total serum bilirubin (TSB) guides treatment, but it needs a blood sample and a laboratory. Transcutaneous bilirubin (TcB) meters reduce blood sampling and are accurate enough to rule out significant hyperbilirubinaemia in many settings [6], but their cost keeps them out of many facilities [7]. Clinicians then rely on looking at the skin. The extent of visible jaundice is only moderately related to bilirubin concentration, varies between observers and performs worst in late preterm infants [8, 9].

Picterus Jaundice Pro (Picterus AS, Trondheim, Norway) was developed for this gap. The user places a colour calibration card on the infant’s chest and photographs it with a smartphone. Software on a remote server checks image quality, corrects for lighting and camera differences, and returns a bilirubin estimate [10]. It received a CE mark in October 2021 as a screening aid. The developers’ data at that time were insufficient to support use in newborns of parents with the darkest skin types (Fitzpatrick 5 and 6), and the certified use was limited to term infants of normal birth weight [10].

Table 1 summarises published comparisons with TSB. Three points matter for our study. First, average bias is often small but the limits of agreement are wide: about 5 mg/dL either side in early studies and wider in some later ones. Second, bias differs by population. The application read low in Mexico and high in Nepal and the Philippines [11], and two studies found that it underestimates high values [12, 13]. That is the dangerous direction for a screening test. Third, performance may be worse in darker skin: in Botswana, sensitivity for TSB of 14.6 mg/dL or more was 64%, against 95% for TcB [13]. A systematic review of smartphone applications judged the certainty of evidence as moderate and asked for well-designed studies at several bilirubin thresholds [14].

**Table 1.** Published comparisons of Picterus Jaundice Pro with total serum bilirubin.

| **Study** | **Infants with paired TSB** | **r** | **Mean difference, mg/dL\*** | **95% limits of agreement, mg/dL** | **Sensitivity / specificity (target)** |
|---|---|---|---|---|---|
| Norway, 2020 [15] | 302 term | 0.84 | 0.0† | −4.9 to 4.9† | 100% / 69% (TSB >14.6) |
| Norway, 2023 [10] | 201 term | 0.85 | −0.6 | −5.3 to 4.1 | 94% / 71% (TSB >14.6) |
| Mexico, Nepal, Philippines, 2025 [11] | 416 | 0.76 | Varied by country | ±5.2 around the mean | 87% / 84% (TSB >13.2) |
| Mexico, 2025 [12] | 164 term | 0.68‡ | −0.9 | −7.6 to 5.9 | 86% / 80% (TSB ≥14.6) |
| Türkiye, 2026 [16] | 24 (≥35 weeks) | 0.72‡ | 1.3 | −4.2 to 6.7 | Not reported |
| Botswana, 2026 [13] | 123 term, dark skin | 0.66 | Low at TSB ≥14.6 | Not in abstract | 64% / not in abstract (TSB ≥14.6) |
| United States, 2026 [17] | 74 (≥35 weeks) | 0.72 | −2.1 | −7.8 to 3.6 | 100% (95% CI 54% to 100%) / 78% (AAP phototherapy) |
| North Macedonia, 2026 [18] | 45, before phototherapy | 0.85 | −2.7 | Not in abstract | Not applicable: all infants met treatment thresholds |

\*Picterus minus TSB, or as reported by the authors where the direction was not stated; converted from µmol/L (÷17.1) where needed. The Türkiye values are reversed from the published TSB minus Picterus. †As tabulated in [12]. ‡Spearman’s ρ; other values are Pearson’s r. AAP, American Academy of Pediatrics; TSB, total serum bilirubin. The Botswana, United States and North Macedonia entries are taken from the abstracts.

A PubMed search on 26 December 2026 found no evaluation of this application from Pakistan. Local evidence matters because skin tone, case mix, lighting, connectivity and staff routines all differ from the settings where it was developed. Results for existing technology support this caution: with a Dräger JM-105 meter in Karachi, TcB sensitivity for TSB of 12 mg/dL or more was 60% in high-risk and 69% in low-risk newborns [19].

### Objectives

The primary objective is to validate Picterus against TSB by estimating the agreement between them in newborns of 35 weeks’ gestation or more who are having blood taken for bilirubin. The secondary objectives are to:

- estimate the sensitivity and specificity of Picterus for bilirubin levels at which clinicians act;
- compare Picterus with TcB and with Kramer’s visual score in the same infants;
- describe how often Picterus fails to give a result, and its repeatability;
- examine whether error differs by skin tone, gestational age, postnatal age, smartphone model and bilirubin level; and
- estimate how many blood tests a Picterus-first pathway would avoid and how many cases it would miss.

## Methods and analysis

### Design and setting

This is a prospective, cross-sectional validation study in which every infant has the index test, the comparators and the reference standard. It is observational: no infant is allocated to an intervention, and the application does not influence care. It takes place in the postnatal wards, step-down neonatal unit and neonatal intensive care unit at the Stadium Road campus, and the postnatal ward at the Karimabad campus, of Aga Khan University Hospital, Karachi. Recruitment will start by 1 January 2027 and finish by June 2027. The protocol follows the STARD 2015 guideline for diagnostic accuracy studies [20] and the relevant items of STARD-AI [21]; the completed checklist is in supplementary file 1.

### Participants

Infants are eligible if they meet all of these criteria:

- gestational age at birth of 35 weeks 0 days or more, and birth weight of 2000 g or more;
- postnatal age over 24 hours and under 14 days;
- blood sampling for TSB already ordered by the clinical team, either for suspected jaundice (Kramer score of 3 or more) or as routine sampling at about 48 hours; and
- written informed consent from a parent or legal guardian.

Infants are excluded if they have a rash or other skin condition at the chest measurement site, signs of an inborn error of metabolism, or any previous phototherapy or blood transfusion. Phototherapy is an exclusion because it lightens exposed skin and separates skin from serum bilirubin. The gestational age and weight limits extend beyond the term, normal-weight infants for whom the device was first certified [10], so late preterm infants will also be reported separately.

Study staff screen the list of bilirubin requests and approach the parents of consecutive eligible infants. A screening log records every infant assessed, whether enrolled, and the reason if not, including infants missed because study staff were unavailable. No blood is taken for the study alone. Each infant contributes one set of measurements, from the first eligible blood draw.

### Measurement sequence

Figure 1 shows the sequence. Kramer score, TcB and Picterus are completed in immediate succession, in that order, and blood is drawn within the next 60 minutes. The Kramer score comes first so that it is not influenced by a device reading. The clock time of each step is recorded. A second Picterus measurement within 60 minutes after the draw is used only to assess repeatability.

**Figure 1.**
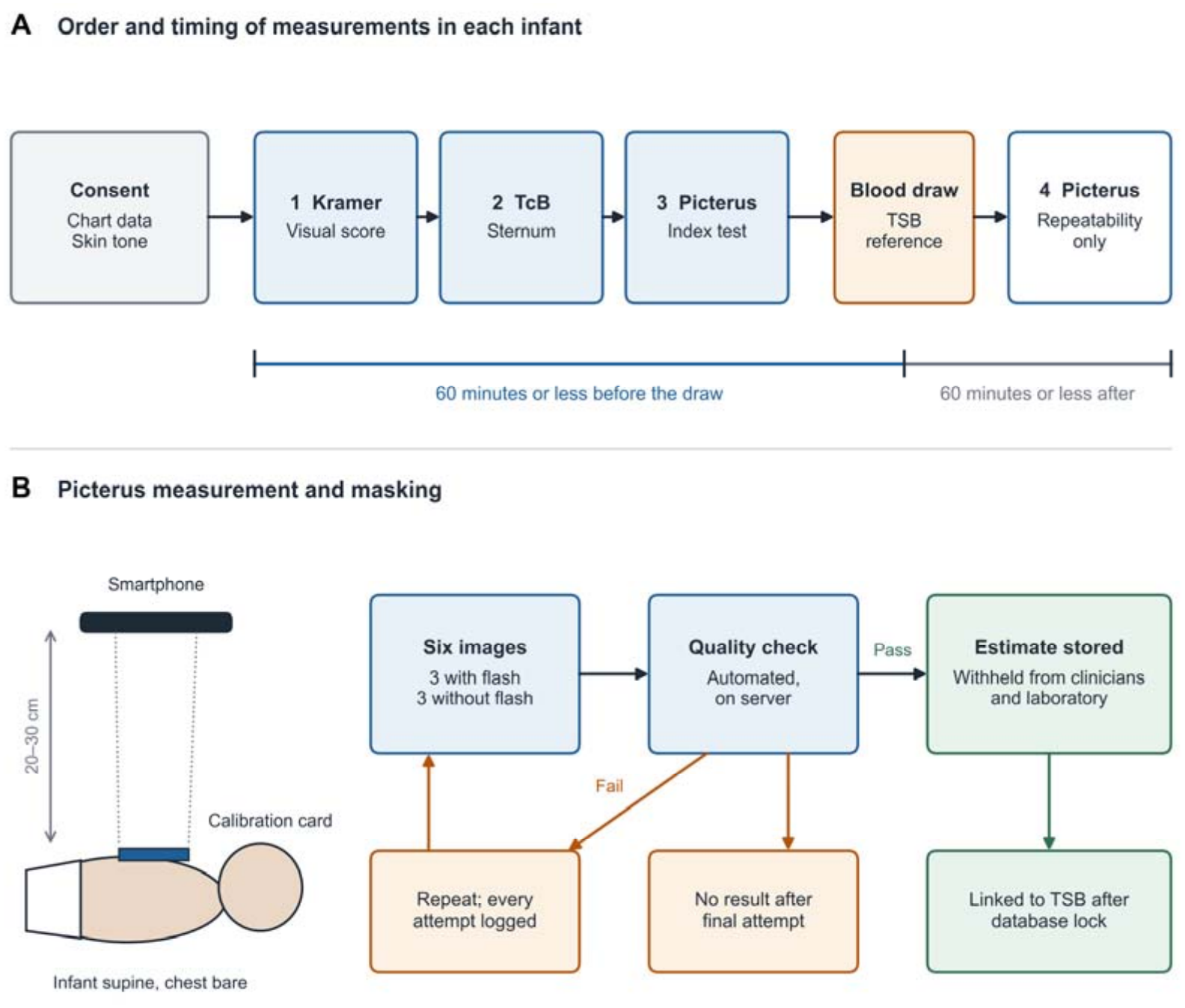
Measurement sequence (A) and Picterus procedure and masking (B). TcB, transcutaneous bilirubin; TSB, total serum bilirubin.

Picterus and TcB operators complete standardised training before recruiting. Supplementary file 1 gives the full measurement procedure.

### Index test

The infant lies supine with the chest exposed. The operator places the calibration card on a flat area over the sternum and holds the smartphone 20 to 30 cm above it. The application takes six images, three with flash and three without, and uploads them for automated quality checks. If they fail, the application asks for a repeat. The operator makes up to three attempts and records the identifier and error message for each. The study uses several smartphone models, because the application is meant to work across devices; the model used for each infant is recorded. Any software update during recruitment will be logged and reported. Measurements are taken in ordinary ward lighting, because that is where the device would be used.

In routine use the application displays its estimate straight away. For this study, operators are instructed to note only the measurement identifier and close the result screen. The estimate is not written on the case report form or in the medical record, and it is not given to clinicians, laboratory staff or parents. Kramer score and TcB are recorded before the Picterus measurement, and the estimate is generated automatically, so sight of a result could not alter any of the three. Estimates are obtained from the server and linked to clinical data by measurement identifier after the clinical database is locked. Any disclosure is recorded.

### Reference standard

TSB is measured in the hospital’s clinical laboratory from a venous or heel-prick sample using the routine automated neonatal total bilirubin assay (Roche Infinity platform; Roche Diagnostics). Samples are protected from light. Sample type, time of draw and any haemolysis flag are recorded. Laboratory staff do not know the Kramer score, TcB or Picterus result. TSB is the reference standard because guideline treatment thresholds are defined by it [22].

### Comparators

TcB is measured on the sternum with a Dräger JM-105 meter (Drägerwerk, Lübeck, Germany), checked according to the manufacturer’s instructions. If a different meter is used, the model is recorded and those infants are left out of the main TcB comparison. Kramer’s score grades the furthest extent of visible jaundice from 1 (head and neck) to 5 (palms and soles) [23]; 0 denotes no visible jaundice. It is treated as an ordinal score and is not converted to a bilirubin value.

### Other data

From the chart we record gestational age, birth weight, sex, date and time of birth (stored in the research database only as age in hours), reason for the blood test, blood group and direct antiglobulin test, glucose-6-phosphate dehydrogenase status where tested, and other neurotoxicity risk factors listed by the American Academy of Pediatrics (AAP) [22]. Skin tone is graded before the bilirubin measurements on the four-category Neomar scale, which was designed for newborns [24]. We chose a neonatal scale because the Fitzpatrick scale describes adult skin.

### Outcomes

Table 2 lists the outcomes. The primary outcome is agreement between Picterus and TSB in mg/dL, expressed as the mean difference and the 95% limits of agreement. We chose agreement because the application reports a bilirubin concentration, and a clinician needs to know how far that number may be from the true value.

**Table 2.** Outcomes and analysis.

| **Outcome** | **Measure** | **Analysis** |
|---|---|---|
| **Primary:** agreement with TSB | Picterus minus TSB, mg/dL | Mean difference and 95% limits of agreement, each with 95% CI; change in difference across the bilirubin range |
| Accuracy at treatment threshold | Target: TSB at or above AAP 2022 phototherapy threshold. Positive test: within 3 mg/dL of the threshold, above it, or ≥15 mg/dL | Sensitivity, specificity, predictive values and likelihood ratios with 95% CI |
| Accuracy at a fixed level | Target: TSB ≥14.6 mg/dL. Positive test: Picterus ≥12.5 mg/dL | As above, plus area under the ROC curve |
| Comparison with TcB | Same infants, same target and rule | Agreement of TcB with TSB; paired differences in sensitivity and specificity with 95% CI |
| Comparison with Kramer score | Positive test: score ≥3; infants having routine sampling only | Paired differences in sensitivity and specificity with 95% CI |
| Measurement failure | First-attempt success; no result after the final attempt | Proportions with 95% CI; reasons for failure |
| Repeatability | Picterus before and after the blood draw | Within-infant standard deviation and repeatability coefficient |
| Differences between groups | Skin tone; gestational age 35–36 v ≥37 weeks; age <72 v ≥72 hours; smartphone model; reason for test | Mean difference and sensitivity in each group; linear regression of the difference on group |
| Triage consequences | Per 1000 infants tested | Blood tests avoided; infants at or above threshold missed; required safety margin |

AAP, American Academy of Pediatrics; ROC, receiver operating characteristic; TcB, transcutaneous bilirubin; TSB, total serum bilirubin.

For diagnostic accuracy we use two target conditions. The first, TSB at or above the infant’s AAP 2022 phototherapy threshold, is the level at which treatment starts. It depends on gestational age, age in hours and neurotoxicity risk factors [22]. The guideline advises a TSB test when TcB is within 3 mg/dL of the phototherapy threshold, above it, or 15 mg/dL or more. We apply the same rule to Picterus and to TcB, so both are tested as they would be used. The second target condition, TSB of 14.6 mg/dL (250 µmol/L) or more, allows comparison with earlier studies. For this target a positive Picterus result is 12.5 mg/dL (214 µmol/L) or more, the cut-off from the developers’ validation study [10]. Cut-offs are fixed in advance and will not be chosen from our data.

### Sample size

The sample size is based on the precision of the primary outcome. Published standard deviations of the difference between Picterus and TSB include 2.7 mg/dL across three middle-income and low-income countries [11] and 3.5 mg/dL in Mexico [12]. With 504 paired measurements, the 95% confidence interval around each limit of agreement would extend 0.40 mg/dL either side at the lower value and 0.52 mg/dL at the higher, using Bland and Altman’s method [25]. We plan to enrol 531 infants to allow for 5% without a usable pair. If losses reach 15%, 451 pairs would still give intervals of 0.42 to 0.55 mg/dL either side.

The precision of sensitivity depends on how many infants have the target condition, which we cannot know in advance (Table 3). In a hospital study in Mexico, 17% of infants having blood taken had TSB of 14.6 mg/dL or more [12]. A similar proportion here would give about 86 cases, and an observed sensitivity of 90% would have a 95% confidence interval of 82% to 95%. If fewer than 50 infants reach a target condition, we will describe sensitivity for that target as imprecise and will not draw conclusions about safety from it. Estimates within skin tone and other groups are exploratory.

**Table 3.** Expected precision of sensitivity with 504 paired measurements.

| **Infants with target condition** | **Number of cases** | **95% CI if observed sensitivity is 90%** | **95% CI if observed sensitivity is 80%** |
|---|---|---|---|
| 5% | 25 | 72% to 97% | 61% to 91% |
| 10% | 50 | 79% to 96% | 67% to 89% |
| 17% | 86 | 82% to 95% | 70% to 87% |
| 30% | 151 | 84% to 94% | 73% to 86% |

Approximate Wilson score intervals.

### Statistical analysis

#### Analysis sets

Figure 2 shows participant flow. The paired set contains infants with a Picterus estimate and a valid TSB drawn within 60 minutes. The intention-to-screen set contains all infants with a valid TSB, including those in whom Picterus gave no result. Missing Picterus or TSB values are reported with reasons and are not imputed.

**Figure 2.**
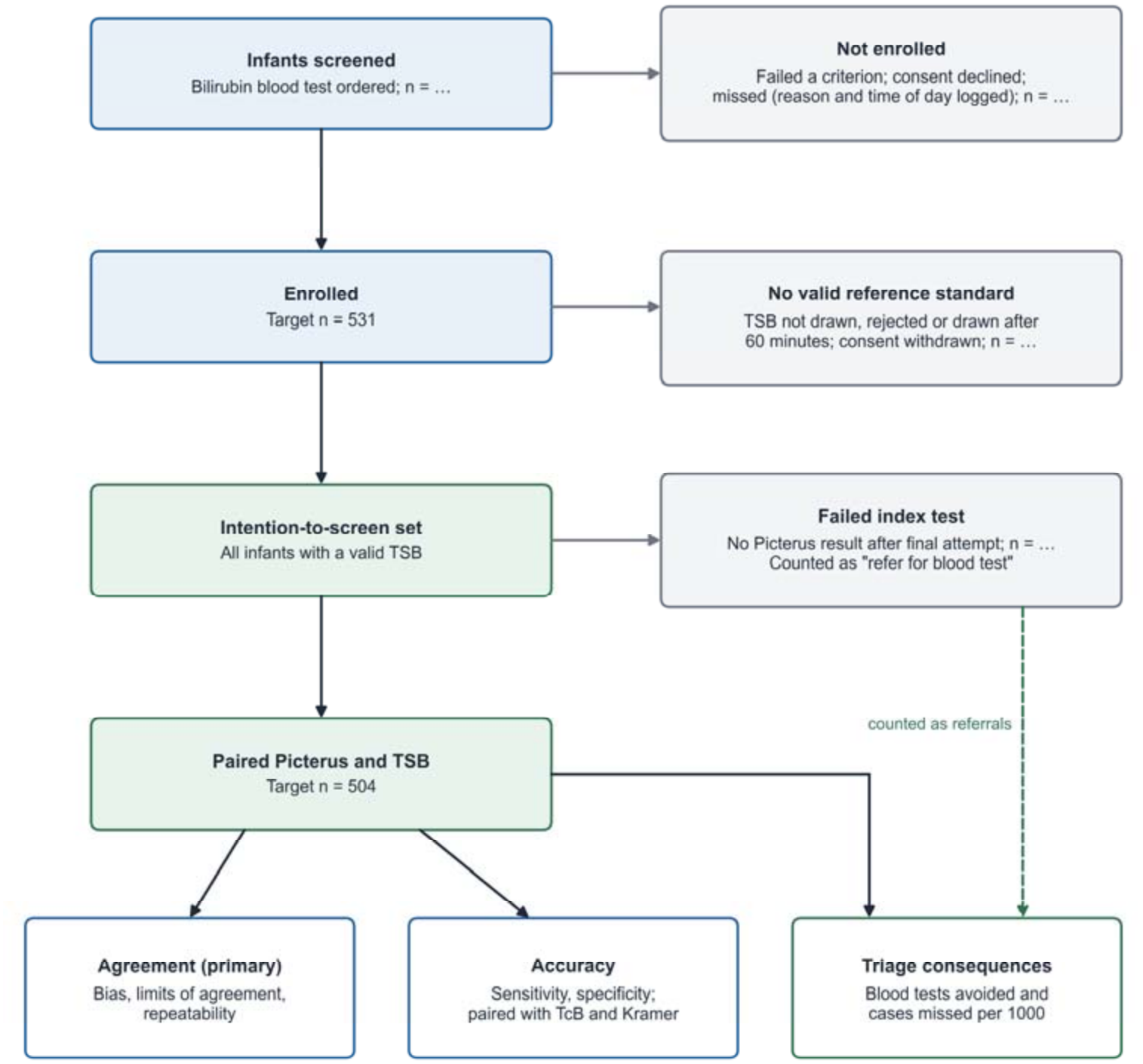
Planned participant flow and analysis sets. TcB, transcutaneous bilirubin; TSB, total serum bilirubin.

#### Agreement

We will plot the difference (Picterus minus TSB) against the mean of the two and calculate the mean difference and 95% limits of agreement with confidence intervals [25]. If the difference or its spread changes with bilirubin level, we will model this by regression and report limits that vary with level. To allow comparison with earlier studies we will also give the mean difference below and at or above a TSB of 14.6 mg/dL, and the correlation coefficient, which will not be interpreted as agreement.

We will judge the limits against the guideline’s 3 mg/dL margin for TcB [22]. If the confidence interval for the lower limit extends below −3 mg/dL, that margin cannot be assumed safe for Picterus. We will then estimate the smallest margin that would have identified at least 95% of infants at or above the phototherapy threshold, with a bootstrap confidence interval, as a hypothesis for later studies.

#### Accuracy

Sensitivity, specificity, predictive values and likelihood ratios will be calculated in the paired set, with Wilson intervals for proportions. For use as a triage test we regard a sensitivity of at least 90%, with a lower confidence limit above 80%, as the minimum worth taking forward to an implementation study. Infants with no recorded neurotoxicity risk factor will be classified using the no-risk-factor threshold; because some factors may not have been tested, a sensitivity analysis will apply the lower, risk-factor threshold to all infants.

#### Comparisons

Picterus and TcB will be compared in infants who have both. The Kramer comparison is limited to infants having routine sampling. In the suspected-jaundice group a Kramer score of 3 or more is itself the reason for inclusion, so specificity cannot be estimated and sensitivity would be inflated.

#### Failed measurements

An infant in whom Picterus gives no result would, in practice, need a blood test. In the intention-to-screen analysis failures therefore count as referrals. We will report results with and without failures side by side, because leaving failures out makes a device look more useful than it is.

#### Triage consequences

For a pathway in which only Picterus-positive or failed infants have blood taken, we will report blood tests avoided and infants at or above the phototherapy threshold who would be missed, per 1000 infants tested. These figures apply to infants already selected for a blood test in hospital and not to community screening.

Analyses will use Stata version 19 (StataCorp, College Station, Texas, USA). The primary analysis is a single estimate. Other results will be presented as estimates with 95% confidence intervals and without claims of statistical significance. Analysis code will be finalised before Picterus and TSB values are linked, and any later change will be reported as such.

### Data management

Data are collected on paper case report forms and entered into an electronic research database under a study number. Names, initials and full dates of birth are not entered. The log linking study numbers to infants is kept in a locked research office accessible only to the principal investigator and authorised staff. The study team checks completeness, measurement times and eligibility during recruitment.

The application retains only the calibration card and the skin visible through it, with the background removed. Images are stored under a measurement identifier on servers in the European Union or with contracted providers elsewhere. Picterus AS receives the images and the pseudonymised study dataset under a data-sharing agreement. The approved consent form tells parents about this transfer.

### Patient and public involvement

During study design, caregivers gave informal feedback on the acceptability of taking images and on the consent form, which led to small changes in the information given to parents and in the workflow. They were not involved in setting the research question or choosing outcomes. A plain-language summary of the results will be available to families on request.

### Ethics and dissemination

The Aga Khan University Ethics Review Committee approved the study on 20 January 2026 (reference 2025-12166-39243). A parent or guardian gives written informed consent before any study measurement. Declining does not affect care.

The study adds little risk: the measurements are non-invasive and no extra blood is taken. Blood sampling and treatment are never delayed for study measurements. All treatment decisions follow TSB and hospital guidelines, and Picterus estimates are not given to clinicians.

Results will be reported according to STARD 2015 and STARD-AI, submitted for open-access publication whatever their direction, and presented to clinicians at both campuses. Differences between this protocol and the final analysis will be listed in the results paper.

## Discussion

This study asks a practical question: if a clinician in Karachi had this application, could it safely decide which newborns need a blood test? Average error alone cannot answer it. We therefore link agreement to a guideline safety margin, test the application at the point where treatment starts, compare it with TcB in the same infants, and count its failures. The last point matters because failure may be common in ordinary use: in one study, 56% of parents reported a failed first attempt [26].

Each possible result would be useful. High sensitivity with an acceptable margin would justify an implementation study in facilities without TcB. A consistent bias might be correctable through recalibration, which would need testing in new infants. Low sensitivity at treatment thresholds, as in Botswana [13], would be a reason not to use the current version for this purpose in our population.

The study has limitations. It is a single-centre study in a private tertiary hospital with trained study staff, so performance in primary care may be worse. All infants already have a reason for a blood test. A TcB-based pathway for deciding who needs TSB has been described at our hospital [27]; where TcB has influenced the decision to take blood, infants with low TcB readings will be under-represented and TcB accuracy will be distorted. The reason for each test is recorded so that this can be examined. Few infants may reach very high bilirubin levels, where errors matter most. Skin tone grading is subjective, and some skin tones may be represented by few infants. Using several smartphone models reflects real use but adds variation, and there may be too few infants per model to compare them precisely. Finally, results apply to the software in use during the study.

## Declarations

### Contributors

SBA contributed to clinical methodology, investigation, recruitment planning, project coordination and critical review of the manuscript. HS and MS contributed to conceptualisation, methodology, literature review, data curation, visualisation and writing of the original draft; HS also contributed to the statistical analysis plan and MS to validation. ASH contributed to conceptualisation, study design, clinical oversight, supervision, resources, project administration, and critical review and editing. NS, HZ, ZH, AR and ZQ contributed to clinical and methodological development, planning of investigation and data collection, and review and editing. All authors approved the final version. ASH is the guarantor.

### Funding

This research received no specific grant from any funding agency in the public, commercial or not-for-profit sectors. Picterus AS will provide the application and calibration cards free of charge.

### Role of the manufacturer

Picterus AS will supply the application and calibration cards free of charge and will receive pseudonymised images and study data. The smartphones belong to the study team. Picterus AS did not comment on the study design and has no role in study conduct, analysis, interpretation or the decision to publish.

### Competing interests

None declared.

### Patient consent for publication

Not applicable.

### Data availability

No data are included in this protocol. De-identified data and analysis code will be available from the corresponding author on reasonable request after publication of the results, subject to ethics committee approval and the data-sharing agreement.

## Notes

### Competing Interest Statement

The authors have declared no competing interest.

