## Supplementary File for "Picterus Jaundice Pro, a smartphone application for estimating bilirubin in newborns in Karachi, Pakistan: protocol for a prospective diagnostic validation study"

Supplementary file 1

Picterus Jaundice Pro, a smartphone application for estimating bilirubin in newborns in Karachi, Pakistan: protocol for a prospective diagnostic validation study

### S1. STARD 2015 checklist

Items are abbreviated. Results items will be completed in the results paper.

| **No.** | **Item** | **Where addressed** |
| --- | --- | --- |
| 1 | Identified as a diagnostic accuracy study (here, a validation study) | Title; Abstract |
| 2 | Structured summary | Abstract |
| 3 | Background, intended use and clinical role of the index test | Introduction |
| 4 | Objectives | Objectives |
| 5 | Data collection planned before the tests were done | Design and setting |
| 6 | Eligibility criteria | Participants |
| 7 | How eligible participants were identified | Participants |
| 8 | Where and when | Design and setting |
| 9 | Consecutive, random or convenience series | Participants (consecutive) |
| 10a | Index test, in enough detail to replicate | Index test; S2 |
| 10b | Reference standard, in enough detail to replicate | Reference standard; S2 |
| 11 | Rationale for the reference standard | Reference standard |
| 12a | Index test cut-offs, prespecified or exploratory | Outcomes; Table 2 (prespecified) |
| 12b | Reference standard cut-offs, prespecified or exploratory | Outcomes; Table 2 (prespecified) |
| 13a | Information available to those performing the index test | Measurement sequence; Index test |
| 13b | Information available to those assessing the reference standard | Reference standard |
| 14 | Methods for estimating or comparing accuracy | Statistical analysis |
| 15 | Handling of indeterminate results | Failed measurements |
| 16 | Handling of missing data | Analysis sets |
| 17 | Analyses of variability in accuracy | Table 2; Sample size (exploratory) |
| 18 | Sample size and how it was determined | Sample size; Table 3 |
| 19–25 | Participant flow, characteristics, cross-tabulation, estimates and adverse events | Results paper; planned flow in Figure 2 |
| 26 | Limitations | Discussion |
| 27 | Implications for practice | Discussion; Key messages |
| 28 | Registration | Not registered |
| 29 | Where the full protocol can be found | This article |
| 30 | Funding and role of funders | Declarations |

### S2. Measurement procedure

1. Confirm that TSB has been ordered, check eligibility and obtain written consent.
2. Record the ward clock time against the phone clock at the start of each shift.
3. Grade skin tone before any bilirubin measurement.
4. Undress the infant to the nappy. Check that the chest is clean, dry and free of rash.
5. Record the Kramer score (0 to 5) and time.
6. Measure TcB on the sternum. Record the value, time, meter model and serial number.
7. Place the Picterus calibration card flat on the chest with the opening over the sternum.
8. Hold the phone 20 to 30 cm above the card. The application takes six images, three with flash and three without.
9. Record the measurement identifier and time. If the quality check fails, record the identifier and message and repeat, up to three attempts in total.
10. Note only the measurement identifier and close the result screen. Do not write down the bilirubin estimate or tell clinicians, laboratory staff or parents. Record any disclosure.
11. Blood is drawn for TSB as already planned, within 60 minutes. Protect the sample from light. Record the exact time and sample type.
12. Repeat steps 7 to 10 within 60 minutes after the draw.

### S3. Data collected

| **Group** | **Variables** |
| --- | --- |
| Screening | Date, eligibility, enrolment, reason not enrolled |
| Infant | Study number, site and unit, gestational age (weeks and days) and dating method, birth weight, sex, age in hours at each measurement, skin tone and assessor |
| Reason for test | Suspected jaundice, routine sampling or other request; whether TcB influenced the request |
| Neurotoxicity risk factors | Blood groups and direct antiglobulin test, G6PD status if tested, albumin if measured, sepsis or clinical instability in the previous 24 hours |
| Kramer score | Score, time, assessor |
| TcB | Value, time, meter model and serial number, operator; reason if not done |
| Picterus | Identifier, time, operator, number of attempts, failure messages, final status, phone model, application version, any disclosure of the result; estimate from server export after database lock. Same fields for the repeat measurement |
| TSB | Value and unit, time of draw, sample type, haemolysis flag, reason if missing; assay and analyser recorded once for the study |
| Protocol adherence | Departures from the sequence or time limits; withdrawal and reason |
